# Sexual Identity, Adolescent Psychological Distress, and Higher Education Attainment in a Contemporary UK Cohort: A longitudinal study

**DOI:** 10.64898/2026.12.01.26369403

**Authors:** Amal R. Khanolkar, Adam Hill, Laia Becares

**Author notes:** **Corresponding author:** Amal R. Khanolkar.

## Abstract

**Background:** Sexual minority (SM) youth experience profound inequities in victimisation and mental health with long-term adverse consequences, possibly including higher education attainment (HEA). No UK study has examined sexual identity differences in HEA (degree completion) including the mediating roles of mental health and victimisation.

**Methods:** Data was from the UK-wide Millennium Cohort Study (N=12,782, SM:22%). Generalised Structural Equation Modelling examined dual parallel mediating roles of mental health (psychological distress) and victimisation in associations (age 17) between sexual identity and HEA (age 23), while accounting for baseline mental health and victimisation at age 14.

**Results:** Adolescent psychological distress, but not victimisation, was the primary driver of subsequent educational inequities. For bisexual individuals, psychological distress was the total mediator, fully accounting for reduced total odds of HEA (Bisexual: indirect OR: 0.70, 95% CI:0.57-0.84; Other SM identities: indirect OR: 0.79, 0.66-0.91). Conversely, for gay/lesbian youth, high psychological distress resulted in a negative indirect effect (indirect OR: 0.81, 0.69-0.93) i.e., suppression that obscures an underlying academic premium, resulting in a significant positive direct effect (direct OR: 1.50, 0.99-2.01; total OR:1.19, 0.75-1.64). Multivariable logistic regression confirmed this negative confounding, with odds of HEA increasing from 1.36 (0.98-1.89) to a significant 1.54 (1.10-2.15) after controlling for psychological distress. In a hypothetical scenario, eliminating psychological distress (counterfactual predictive-margins) would increase HEA by 6–8% across all groups (e.g., heterosexual:32%→40%; gay/lesbian:41%→48%).

**Conclusion:** The longitudinal mechanisms linking sexual identity to HEA vary significantly by SM-subgroup. Adolescent psychological distress fully mediates the academic disadvantage in bisexual youth, but functions as a suppressor masking the underlying academic resilience of gay and lesbian individuals.

## Introduction

Higher educational attainment (HEA, post-secondary or university/tertiary education) is a dynamic phenomenon strongly linked to better social and health outcomes across the life course including higher income and increased financial stability, greater wellbeing, life satisfaction and reduced morbidity and mortality(1–3). Sociodemographic characteristics like childhood socioeconomic circumstances, ethnicity, and gender influence HEA(4). More recently, there is growing interest in the patterning of HEA by sexual identity. An emerging body of evidence shows that HEA varies significantly by sexual identity(5). The most consistent evidence shows that gay men are more likely to have HEA than heterosexual men regardless of ethnicity(5–7). Bisexual individuals, especially bisexual women are less likely to have HEA, whereas the evidence base on lesbian women is less consistent(6, 7). These findings vary significantly between older and younger cohorts, by country, study design and sexual identity operationalisation(5, 8). These higher HEA rates among some sexual minority groups appear counterintuitive given their disproportionate exposure to adverse social environments throughout adolescence, including peer victimisation, bullying, other minority stressors and institutional heteronormativity which typically reduce HEA. However, sexual minority individuals may purposefully pursue higher education to escape perceived less welcoming or inclusive ‘blue-collar occupations’, secure financial stability and social benefits like the ability to select less discriminatory occupations and environments. Furthermore, universities are perceived as safer, more progressive spaces for identity disclosure and community formation, especially in urban centres(9, 10).

Most evidence on sexual identity and HEA stems from the United States (USA). In the United Kingdom (UK), quantitative administrative data consistently reveal higher rates of higher education participation among lesbian, gay, and bisexual (LGB) individuals, though outcomes vary by gender, subject choice, and LGB subgroup(11, 12). Population-level 2021 UK Census data show that 47.4% of gay or lesbian adults hold degree-level qualifications compared to 33.8% of heterosexual peers(13). Linked Census and Higher Education Statistics Agency (HESA) analyses confirm a modest higher-representation of LGB individuals in higher education relative to age-matched peers(11). At university entry, records indicate higher average A-level grades among LGB+ applicants, particularly gay men, especially in arts and humanities disciplines (12, 14). Office for Students regulatory data further show full-time LGB undergraduates are more likely to achieve a First or 2:1-degree than heterosexual peers(15). However, these administrative data cannot account for developmental stressors and life course mechanisms driving these differences

UK-based longitudinal cohort studies corroborate these trends and contextualise some of these findings. The UK Household Longitudinal Study (UKHLS) showed higher upward intergenerational educational mobility among gay men(6). Cross-cohort comparisons using the British Cohort Study (BCS70) and Next Steps (individuals born in 1970 and 1990, respectively) highlight persistent university attainment advantages alongside narrowing gender gaps over time. Similarly, the Millennium Cohort Study (MCS) revealed that gay and bisexual youth outperform heterosexual youth in secondary grades and tertiary expectations(3), whereas Avon Longitudinal Study of Parents and Children (ALSPAC) findings indicate that university participation interacts with early-onset mental health and service-use disparities among sexual minority youth(16).

Despite these insights, existing UK evidence faces critical methodological limitations. Administrative datasets lack crucial pre-university longitudinal data on key determinants like adolescent mental health and bullying/victimisation and confounders like ethnicity and childhood socioeconomic circumstances. Further, prior UK research utilising contemporary birth cohorts has primarily evaluated short-term adolescent outcomes like high school GCSE attainment or tertiary expectations in adolescence(3). Other studies examining structural discrimination or bullying have only examined subsequent adult life satisfaction or early-career trajectories within older datasets like Next Steps(17). Importantly, research rarely disentangles the competing mechanisms linking sexual identity to long-term educational outcomes or adequately accounts for pre-existing psychological distress and peer victimisation *prior to* mid-adolescence. This is despite the robust body of global evidence on pronounced inequities in mental health and peer victimisation experienced by sexual minority adolescents(18–21).

This study bridges these distinct gaps in existing evidence by providing the first comprehensive early life-course mediation analysis of objective HEA (completing a university degree) within a contemporary UK setting. Utilizing data from across adolescence and early adulthood from the MCS, we examined the parallel mediating roles of victimisation and mental health associations between sexual identity at age 17 and HEA at age 23. Crucially, by executing a Generalized Structural Equation Model (GSEM)(22), this study moves beyond basic regression associations to isolate the divergent, concurrent mechanisms of parallel mediation and statistical suppression operating across distinct sexual identity groups.

## Materials and methods

The Millennium Cohort Study (MCS) is a UK-wide birth-cohort study following 19,519 children born in 2000–2002. Participants have been followed over eight sweeps (9 months, 3/5/7/11/14/17 and 23 years of age)(23). Detailed information on the study, sampling and survey design can be found at: https://cls.ucl.ac.uk/cls-studies/millennium-cohort-study/. Briefly, a nationally representative birth-cohort from across the UK was recruited and included children living in non-household situations and those not born in the UK but lived in the country at recruitment. The sampling strategy was to recruit 100% of eligible children living in geographically defined areas of residence (electoral wards as defined before the 2001 national census) during the eligible period. A stratified cluster sampling design was used to ensure adequate representation of families living in disadvantaged areas and children from ethnic minority groups and those growing up in the smaller UK nations were intentionally over-samples (sample weights ensure national representativeness) with an overall 72% response rate. Attrition across sweeps was predicted by single-parent families, lower-income occupation and lower educational level, Black ethnicity and male sex. The STrengthening the Reporting of OBservational studies in Epidemiology (STROBE) were followed in the reporting of this manuscript.

### Sexual identity (SI)

SI–our main exposure–was self-reported at age 17. Participants could choose from one of eight options (Supplemental Table 1) and were categorised into: (1)Completely heterosexual, (2)Mainly heterosexual, (3)Bisexual, (4)Gay or lesbian and (5)Other sexual minority identities (OSI). Due to small numbers, the OSI category included those who chose the options ‘other’ and ‘prefer not to say (PNTS)’. Numbers were too small for separate categories.

### Participant’s higher education attainment (HEA)

This was a binary variable assessed at age 23 and consisting of no higher education vs having a university degree (first degree, PGCE, master’s or PhD).

### Mental health

Mental health was assessed by repeated and self-reported measures of psychological distress at ages 14 and 17. At age 14, psychological distress (symptoms of depression/anxiety) was assessed using the self-reported 13-item Short Mood and Feelings Questionnaire (SMFQ) and at age 17 by the 6-item Kessler psychological distress scale (K6). Continuous summary scores for both scales were categorised into binary variables indicating those with no psychological distress vs those having symptoms of psychological distress using validated cut-offs(24, 25).

### Experiences of bullying and victimisation across adolescence

At ages 11 and 14, bullying was assessed by two identical questions “How often do your brothers or sisters hurt you or pick on you on purpose?” and “How often do other children hurt you or pick on you on purpose?” A third question “How often do other children bully you online?” was additionally asked at age 14 only. All three questions had the same seven options: most days, once a week, once a month, every few months, less often and never. For each question, we created a binary variable that grouped adolescents into 1. Frequent bullying (most days and about once a week) or 2. Less frequent/never (all other options) as previously(18). Next, we created an overall bullying variable at each age to indicate those who reported bullying vs those who did not.

Victimisation was assessed at ages 14 and 17 with the question: “In the past 12 months has anyone done any of these things to you?” and participants could choose ≥1 options from 1.Insulted/threatened/shouted at, 2.Experiences of physical violence, 3.Hit or used a weapon, 4.Had something stolen and 5.Been sexually assaulted. At each age we created a binary variable to indicate no experiences of victimisation vs ≥1 experiences of victimisation.

### Sociodemographic covariates

These included ethnicity, assigned sex at birth (sex), and parental income. Ethnicity was self-reported by participants at age 14. Any missing information on ethnicity was first replaced with self-reported data from age 11 and subsequently by parent reported ethnicity from the age 3 sweep. Sex was assessed at the birth sweep. For analyses, ethnicity was coded as a binary variable (White vs ethnically minoritised). Parental income was used as an indicator of socioeconomic position ascertained at age 11. Household income (Organisation for Economic Co-operation and Development UK) was categorised into equalised quintiles (where quintiles 1 and 5 represent the lowest and highest income quintiles respectively). Missing data on parental income was first replaced by data from the age 14 followed by the age 3 sweeps.

Complete details including the original questions, all component items of scales, questions across all sweeps, how these were operationalized for analyses (including references) and how missing data were addressed (multiple imputation) are listed in Supplemental Table 1 and Supplemental Methods. All analyses were run using the imputed dataset including 12,782 individuals.

### Statistical Analysis

We first examined associations between sexual identity and HEA using multivariable logistic regression: assessing crude/unadjusted associations (Model 1), adjusted for sex at birth, ethnicity and parental income (Model 2), additionally adjusted for binary indicators of mental health at ages 14 and 17 (Model 3), and additionally adjusted for bullying at age 14 and victimisation at ages 14 and 17.

Next, we conducted parallel mediation analysis using Generalized Structural Equation Modelling (GSEM, Supplemental Figure 1) evaluating pathways between sexual identity and HEA at age 23(26). Following a strict chronological sequence, all equations simultaneously adjusted for baseline (age 14) sociodemographic, mental health and bullying confounders to isolate pathways from sexual identity via concurrent binary mental health and victimisation mediators at age 17 to degree completion at age 23. Because both age 17 mediators were binary and measured contemporaneously, they were specified in parallel and conditional on baseline covariates rather than estimating residual correlation or imposing untestable temporal ordering.

To mitigate attrition bias and increase statistical power, missing data were handled via Multiple Imputation by Chained Equations (MICE; 40 datasets) with survey probability weights applied for population representativeness. Total, direct, and indirect effects were decomposed on the log-odds scale using non-linear parameter combinations via the Delta method (‘nlcom’), ensuring valid standard errors across imputed matrices and exponentiated to estimate Odds Ratios (OR) with 95% confidence intervals (see Supplemental Methods).

Further, for ease of interpretation, we estimated conditional adjusted predicted probabilities from the non-linear GSEM parameters. Using post-estimation predicted margins tracking, we simulated university attendance rates per 100 individuals, comparing youth experiencing psychological distress at age 17 against a counterfactual scenario where this distress was fully mitigated. These predicted probabilities were visualised. All models were run with surveys weights and using Stata MP Version 19.

## Results

Table 1 displays the descriptive characteristics of the study sample which included 12,782 individuals (22% sexual minority). Greater proportions of sexual minority (gay/lesbian:46%, mainly heterosexual:48%) individuals reported HEA than heterosexual (39%), bisexual (39%) and OSI/PNTS (33%) peers.

**Table 1.** Descriptives characteristics of the study population: 12,782 individuals from the Millennium Cohort Study.

| **Sexual identity** | **Higher education attainment** |  |  | **Mental health at age 14<sup>1</sup>** |  |  | **Mental health at age 17<sup>2</sup>** |  |  | **Bullying at age 14** |  |  | **Victimisation at age 14** |  |  | **Victimisation at age 17** |  |  |
|  | % | 95% CI |  | % | 95% CI |  | % | 95% CI |  | % | 95% CI |  | % | 95% CI |  | % | 95% CI |  |
|---|---|---|---|---|---|---|---|---|---|---|---|---|---|---|---|---|---|---|
| Heterosexual | 39 | 37 | 41 | 24 | 22 | 25 | 11 | 10 | 12 | 29 | 27 | 30 | 47 | 46 | 49 | 43 | 42 | 44 |
| Mainly heterosexual | 48 | 43 | 52 | 39 | 35 | 42 | 26 | 23 | 29 | 36 | 32 | 40 | 57 | 53 | 62 | 54 | 51 | 58 |
| Bisexual | 39 | 35 | 44 | 51 | 47 | 56 | 42 | 38 | 46 | 39 | 35 | 44 | 61 | 56 | 65 | 61 | 56 | 65 |
| Gay/lesbian | 46 | 39 | 53 | 51 | 43 | 58 | 34 | 27 | 40 | 50 | 42 | 57 | 65 | 58 | 71 | 61 | 54 | 68 |
| OSI/PNTS | 33 | 25 | 41 | 48 | 40 | 56 | 36 | 29 | 43 | 42 | 34 | 50 | 56 | 48 | 65 | 50 | 42 | 58 |
| **Sexual identity** | **Sex at birth** |  |  | **Ethnicity** |  |  | **Parental income lowest quintile** |  |  | **Parental income highest quintile** |  |  |  |  |  |  |  |  |
|  | % | 95% CI |  | % | 95% CI |  | % | 95% CI |  | % | 95% CI |  |  |  |  |  |  |  |
| Heterosexual | 46 | 45 | 47 | 15 | 13 | 18 | 13 | 11 | 14 | 28 | 26 | 30 |  |  |  |  |  |  |
| Mainly heterosexual | 62 | 59 | 66 | 14 | 11 | 17 | 8 | 6 | 10 | 38 | 33 | 42 |  |  |  |  |  |  |
| Bisexual | 74 | 71 | 78 | 10 | 7 | 13 | 11 | 8 | 13 | 34 | 30 | 39 |  |  |  |  |  |  |
| Gay/lesbian | 56 | 49 | 64 | 6 | 3 | 9 | 11 | 7 | 16 | 31 | 24 | 39 |  |  |  |  |  |  |
| OSI/PNTS | 69 | 62 | 77 | 16 | 10 | 22 | 16 | 11 | 22 | 27 | 19 | 34 |  |  |  |  |  |  |

Note: Estimates with 95% CIs are based on multiply imputed data. 1. Assessed using the Short Mood and Feelings Questionnaire (SMFQ) 2. Assessed using the Kessler Psychological distress scale (Kessler short or K6). OSI: other sexual identities, PNTS: prefer not to say.

### Overall associations between sexual identity and higher education attainment

Table 2 displays the odds ratios (OR) for the associations between sexual identity and HEA at age 23. In the unadjusted Model 1, mainly heterosexual (OR 1.43, 95% CI [1.23, 1.67]) and gay/lesbian individuals (OR 1.34, 1.01-1.79) had significantly higher odds of university degree attainment than heterosexual peers. Bisexual and other sexual identities showed no significant differences.

**Table 2.** Associations between sexual identity and higher education attainment in 12,782 individuals from the Millennium Cohort Study with sequential adjustment for covariates.

|  | **Model 1** |  | **Model 2** |  | **Model 3** |  | **Model 4** |  |
|  | **OR** | **95% CI** | **OR** | **95% CI** | **OR** | **95% CI** | **OR** | **95% CI** |
|---|---|---|---|---|---|---|---|---|
| **Sexual identity** |  |  |  |  |  |  |  |  |
| Heterosexual | 1 |  | 1 |  | 1 |  | 1 |  |
| Mainly heterosexual | **1.43** | **1.23,1.67** | **1.20** | **1.02,1.42** | **1.29** | **1.09,1.53** | **1.30** | **1.09,1.53** |
| Bisexual | 1.03 | 0.86,1.23 | 0.86 | 0.71,1.05 | 0.99 | 0.81,1.21 | 1.00 | 0.82,1.22 |
| Gay/lesbian | **1.34** | **1.01,1.79** | 1.36 | 0.98,1.89 | **1.54** | **1.10,2.15** | **1.54** | **1.10,2.14** |
| OSI/PNTS | 0.77 | 0.53,1.13 | 0.74 | 0.49,1.10 | 0.83 | 0.55,1.23 | 0.82 | 0.55,1.22 |
| **Sex at birth** |  |  |  |  |  |  |  |  |
| Male |  |  | 1 |  | 1 |  |  |  |
| Female |  |  | **1.70** | **1.53,1.89** | **1.81** | **1.64,2.01** | **1.77** | **1.60,1.96** |
| **Ethnicity** |  |  |  |  |  |  |  |  |
| White |  |  | 1 |  | 1 |  |  |  |
| Non-White |  |  | **2.04** | **1.75,2.39** | **2.02** | **1.73,2.36** | 2.00 | 1.72,2.34 |
| **Parental income** |  |  |  |  |  |  |  |  |
| Lower quintile |  |  | 1 |  | 1 |  |  |  |
| Quintile 2 |  |  | **1.40** | **1.14,1.71** | **1.41** | **1.15,1.73** | **1.42** | **1.16,1.74** |
| Quintile 3 |  |  | **2.06** | **1.70,2.50** | **2.05** | **1.69,2.48** | **2.07** | **1.70,2.51** |
| Quintile 4 |  |  | **3.82** | **3.12,4.67** | **3.76** | **3.07,4.60** | **3.78** | **3.09,4.63** |
| Highest quintile |  |  | **6.57** | **5.37,8.04** | **6.41** | **5.24,7.84** | **6.47** | **5.29,7.91** |
| **Mental health at 14<sup>1</sup>** |  |  |  |  |  |  |  |  |
| Yes |  |  |  |  | **0.84** | **0.73,0.96** | 0.84 | 0.71,1.01 |
| **Mental health at 17<sup>2</sup>** |  |  |  |  |  |  |  |  |
| Yes |  |  |  |  | **0.70** | **0.60,0.81** | **0.71** | **0.60,0.83** |
| **Bullying at age 14** |  |  |  |  |  |  |  |  |
| Yes |  |  |  |  |  |  | 1.03 | 0.91,1.17 |
| **Victimisation at age 14** |  |  |  |  |  |  |  |  |
| Yes |  |  |  |  |  |  | 0.92 | 0.81,1.03 |
| **Victimisation at age 14** |  |  |  |  |  |  |  |  |
| Yes |  |  |  |  |  |  | 0.94 | 0.84,1.07 |

1.Mental health assessed using the SMFQ at age 14. 2. Mental health assessed using the Kessler psychological distress scale at age 17. Numbers in bold indicate 95% CIs that do not include zero.
OSI: other sexual minority identities, PNTS: prefer not to say.

Adjusting for sociodemographic factors (Model 2) attenuated the mainly heterosexual advantage (OR 1.20, 1.02-1.42) and associations for the gay/lesbian group was no longer statistically significant (OR 1.36, 0.98-1.89). In the fully adjusted Model 4, controlling for longitudinal mental health revealed significant higher odds for HEA for gay/lesbian (OR 1.54 1.10-2.14) and mainly heterosexual (OR 1.30, 1.09-1.53) individuals. Poor mental health at age 14 (OR 0.84, 0.73-1.00) and at age 17 (OR 0.71, 0.60-0.83]) were independently associated with lower odds for HEA. Neither bullying nor victimisation at ages 14 and 17 was associated with HEA at age 23.

### Mediation results

Table 3 presents the direct (DE), indirect (IE), and total effects (TE) of stratified sexual identity groups on HEA at age 23 compared with heterosexual individuals. For all sexual minoritised groups, psychological distress was a significant negative mediator reducing odds of HEA (Indirect adjusted ORs: mainly heterosexual=0.84, bisexual=0.70, gay/lesbian=0.81, other/PNTS=0.79). For the mainly heterosexual group, a significant positive DE on HEA was observed (adjusted OR 1.29, 1.07-1.50). However, this was counteracted by a significant negative IE operating via mental health (aOR 0.84, 0.76-0.93). The IE path via victimisation was not significant, resulting in a non-significant TE. Conversely, bisexual individuals had lower odds for HEA, demonstrating a negative TE (aOR 0.65, 0.48-0.82). While the DE was statistical insignificant (p=0.596), this deficit was explicitly driven by a strong, significant negative IE via mental health at age 17 (aOR 0.70, 0.57-0.84). The structural pattern observed for gay and lesbian individuals was different. This group experienced a near significant positive DE on HEA (aOR 1.50, 0.99-2.01), which was severely depressed by a significant negative IE via mental health (aOR 0.81, 0.69-0.93). However, the net TE was non-significant (p=0.348).

**Table 3.** Estimates for indirect, direct and total effect pathways between sexual identity and higher educational attainment at age 23.

| **Sexual identity** | **Pathways between sexual identity, mediators & HEA** | **OR** | **Std. error** | **P-value** | **95% CI** |
|---|---|---|---|---|---|
| **Heterosexual** |  | **Ref** |  |  |  |
| **Mainly heterosexual** |  |  |  |  |  |
|  | **Direct effect** | **1.29** | **0.11** | **0.003** | **1.07-1.50** |
|  | **Indirect via mental health** | **0.84** | **0.04** | **0.001** | **0.76-0.93** |
|  | **Indirect via victimisation** | 0.99 | 0.02 | 0.408 | 0.95-1.02 |
|  | **Total effect** | 1.07 | 0.11 | 0.510 | 0.86-1.28 |
| **Bisexual** |  |  |  |  |  |
|  | **Direct effect** | 0.94 | 0.10 | 0.596 | 0.75-1.14 |
|  | **Indirect via mental health** | **0.70** | **0.07** | **0.001** | **0.57-0.84** |
|  | **Indirect via victimisation** | 0.98 | 0.03 | 0.469 | 0.92-1.04 |
|  | **Total effect** | **0.65** | **0.09** | **0.001** | **0.48-0.82** |
| **Gay/lesbian** |  |  |  |  |  |
|  | **Direct effect** | **1.50** | **0.26** | **0.021** | **0.99-2.01** |
|  | **Indirect via mental health** | **0.81** | **0.06** | **0.006** | **0.69-0.93** |
|  | **Indirect via victimisation** | 0.98 | 0.02 | 0.453 | 0.94-1.03 |
|  | **Total effect** | 1.19 | 0.23 | 0.348 | 0.75-1.64 |
| **Other sexual minority identities** |  |  |  |  |  |
|  | **Direct effect** | 0.78 | 0.15 | 0.215 | 0.48-1.09 |
|  | **Indirect via mental health** | **0.79** | **0.06** | **0.003** | **0.66-0.91** |
|  | **Indirect via victimisation** | 1.00 | 0.01 | 0.914 | 0.98-1.02 |
|  | **Total effect** | **0.62** | **0.13** | **0.021** | **0.36-0.87** |

Numbers in bold indicate 95% CIs that do not include zero.

Individuals identifying with other sexual identities had a significant reduced odds for HEA (TE: aOR 0.62, 0.36-0.87). Like the bisexual group, this was primarily mediated by the negative IE of age 17 mental health (aOR 0.79, 0.66-0.91). Importantly, across all four sexual minority groups, victimisation at age 17 was not a statistically significant mediator for HEA. Estimates for all other associations including between baseline factors at age 14 and HEA are displayed in Supplemental Table 2.

Figure 1 illustrates counterfactual predictive margins for HEA by sexual identity, contrasting poor mental health at age 17 against a simulated scenario where poor mental health is fully mitigated (i.e., absent). Eliminating poor mental health reveals a significant increase in higher education attainment probabilities across all groups. In the presence of poor mental health, 42% of mainly heterosexual, 41% of gay/lesbian individuals attainted a higher education, followed by bisexual (35%), heterosexual (32%), and other sexual identities (29%).

**Figure 1.**
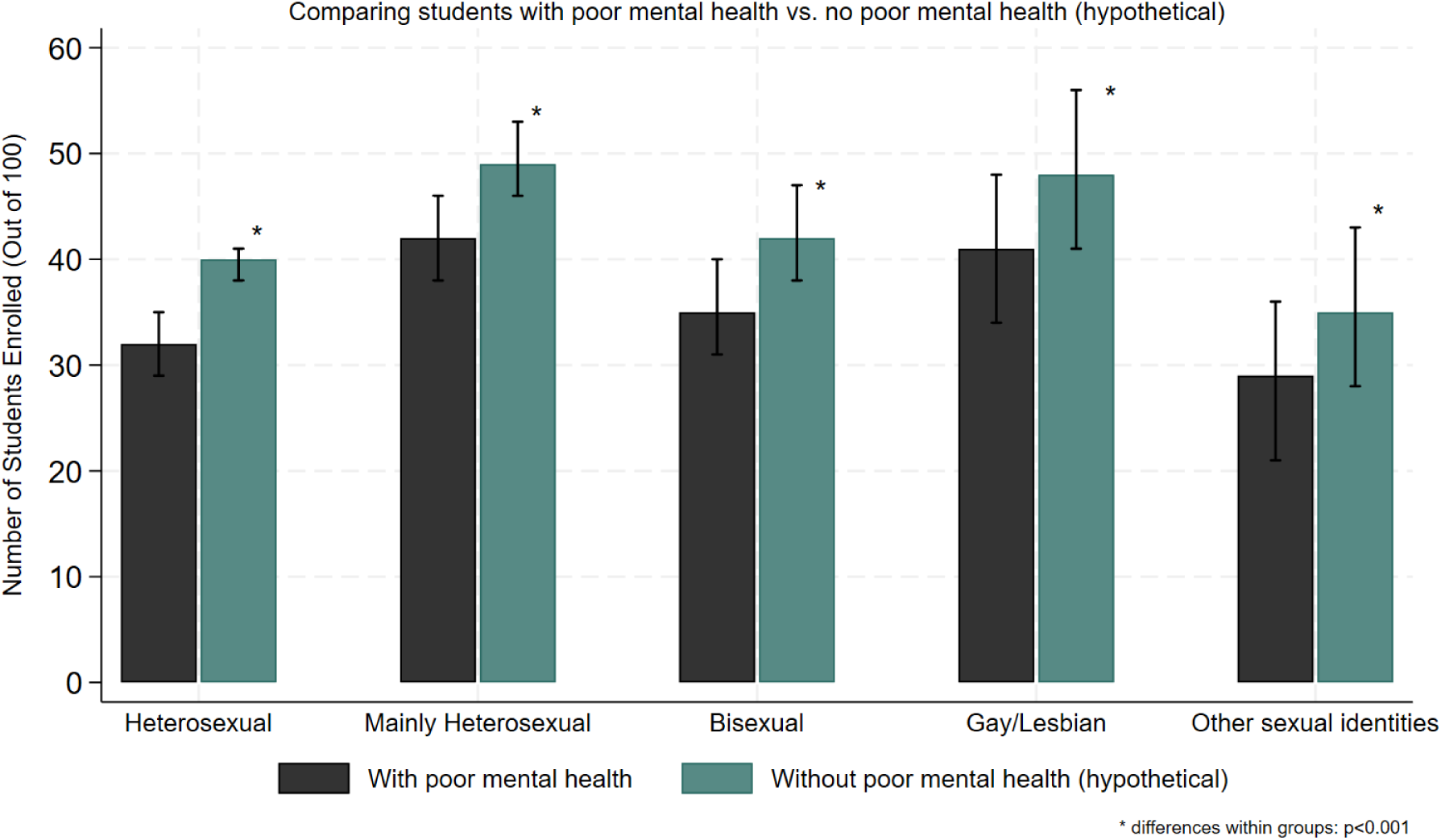
**Adjusted predicted higher educational attainment (per 100 students) by sexual identity and mental health (psychological distress) at age 17** Note: The 95% CIs for the predicted probabilities overlap due to global model uncertainty across covariates, but the conditional within sexual identity group contrasts (the difference between the bars) are directly derived from the significant psychological distress path coefficient. Because these margins evaluate a direct counterfactual shift holding all baseline confounders constant, the relative increase in probability remains statistically significant despite overlapping CIs.

However, the simulated situation where poor mental health was completely absent shifts the entire HEA baseline upward by 6–8%. Absolute probabilities increase to 49% for mainly heterosexual, 48% for gay/lesbian, 42% for bisexual, 40% for heterosexual, and 35% for other sexual identity groups. While this intervention substantially improves absolute HEA, significant inequities between groups persist, demonstrating that adolescent mental health is a key determinant of absolute success but does not fully account for baseline structural inequalities.

## Discussion

This study revealed strong differences in how adolescent minority stressors translate into objective HEA at age 23 across sexual identity groups. Our dual mediation framework found that poor mental health (psychological distress), rather than victimisation, was a predictor of HEA inequalities. For bisexual and other sexual identity groups, mid-adolescent psychological distress operated as a total mediator resulting in significant negative indirect effects that fully accounted for their observed reduced total odds of HEA. Conversely, we found a contrasting effect among gay/lesbian youth; while multivariable logistic regression revealed that they face a significant conditional educational advantage over heterosexual peers only after adjusting for mental health, the GSEM pathways unpack this mechanism by suggesting their substantial positive direct effect is actively suppressed by the negative indirect effect of psychological distress (i.e., competing mechanisms). This underlying academic premium remains obscured or completely hidden by mental health confounding in unadjusted models but is revealed via a classic suppression configuration (negative confounding) once psychological distress is statistically controlled.

### Strengths & limitations

A key strength is the prospectively collected data from a large nationally representative UK birth cohort, which provided sufficient statistical power to examine educational outcomes across distinct sexual minority subgroups. We included mental health and victimisation assessed in both early and late adolescence capturing the developmental timeline of these stressors. Methodologically, examining associations between sexual identity and HEA using multivariable logistic regression and GSEM allowed us to uncover complex indirect pathways and statistical suppression that would otherwise remain hidden in conventional single-equation frameworks. We used multiple imputation to minimise attrition and missing data while preserving statistical power. Complex survey weights corrected for non-random response patterns, restoring national population representativeness for contemporary UK young adults. Finally, by analysing mental health and bullying together in the same model, we isolated the unique impact of psychological distress on degree attainment without its effects being confused with those of victimisation.

A notable limitation is that sexual identity, psychological distress and victimisation were assessed at age 17, preventing establishing temporal precedence between sexual identity, and late adolescence mental health and victimisation. However, we hypothesise that sexual identity develops across early to mid-adolescence in most individuals, especially among younger cohorts like the MCS(27, 28). Further, by controlling for baseline mental health and bullying/victimisation at age 14, our models evaluate relative change in internalizing morbidity, effectively isolating the escalation of psychological distress and victimization that co-occurs with peak adolescent identity development (ages 14-17). Second, our primary outcome—university attendance at age 23—remains longitudinal assessed six years after sexual identity. Additionally, a sequential pathway (victimisation → mental health) was not tested because GSEM framework constraints prohibit modelling directional paths between concurrent binary endogenous mediators, rendering a parallel model mathematically necessary.

We lacked data on other unmeasured minority stressors or relevant factors which might moderate associations (like access to peer support groups, being open about sexual minority identities with family and friends). As age 17 mental health and victimisation were measured contemporaneously and operationalised as binary indicators, they were specified as parallel mediators conditional on baseline covariates at age 14 rather than estimating residual correlation or imposing a temporal ordering between them. Future longitudinal studies with more frequent waves should examine sequential mediation pathways between peer victimisation and subsequent psychological distress and also include other relevant factors like coming out and minority stressors to fully untangle the causal sequencing. Finally, prior research shows that HEA differs by gender within sexual minority groups. We could not run sex-stratified GSEM models primarily because of sample size constraints within sexual minority groups, and further stratification would compromise statistical power and introduce numerical instability into the complex parallel GSEM parameter estimations. We mitigated this limitation by explicitly adjusting for sex as a baseline covariate across all models, ensuring main-effect adjustment for sex-distributions. While pooling sexes establishes a strong first exploratory study in the UK-context, future studies require larger samples to analyse these parallel pathways separately by sex. It is possible that not all individuals have achieved their full academic potential by age 23. Future studies with longer follow-up should investigate how our reported associations might change over time.

### Contextualisation of findings

Our study is the first in the UK to report longitudinal associations between sexual identity and HEA including the role of mental health and victimisation limiting national comparisons. However, substantial evidence from the USA has reported sexual identity differences in higher education completion largely using longitudinal survey data. But only a smaller subset of these studies has accounted for adolescent minority stress, including experiences of victimisation. Studies using the National Longitudinal Study of Adolescent to Adult Health (Add Health) and the High School Longitudinal Study of 2009 demonstrate that sexual identity operates as a primary axis of educational stratification(5, 7). These studies reveal that sexual minority men (mainly heterosexual and gay) have higher rates of college completion or degree attainment, and that bisexual individuals, particularly women, and to a lesser extent contemporary lesbian women, are less likely to complete college education. These differences persist after adjusting for family background, hostile school climates and adolescent psychological distress. Mittleman showed that gay men report higher levels of academic premium across different birth cohorts and ethnicities, despite experiencing significantly higher levels of school-based victimisation. While these studies adjusted for various measures of minority stress, none evaluated psychological distress using a validated clinical instrument alongside victimisation as in our prospective study(5). Another study also using Add Health data found developmental timing of sexuality determined college completion differently between men and women with same-sex sexuality(29). More recent contemporary UK studies including data from the MCS have showed that gay boys outperform heterosexual peers in high-school grades and expectations of attending university, whereas lesbian girls had similar outcomes to heterosexual peers(3). Interestingly, bisexual individuals (regardless of gender) and in contrast to findings from the USA experienced positive educational outcomes in high school. Our current study is the first in the UK to use life-course parallel mediation analysis mapping multi-wave adolescent stressors directly onto objective HEA at age 23. While psychological distress at age 17 significantly mediated and suppressed HEA across all sexual minority groups, gay/lesbian individuals had significantly higher odds (OR=1.50) for HEA driven entirely by a positive direct effect. In line with broader literature, this likely reflects a distinct future-oriented coping mechanism and potential resilience among gay and lesbian youth who might pursue HEA as a pathway to more progressive spaces and ultimately safer occupational environments(9). Bisexual individuals and those of other sexual minority identities face persistent and different forms of stigma and discrimination including well documented higher levels of poorer mental health compared to gay/lesbian and mainly heterosexual peers which does not allow them to overcome structural disadvantage(30).

Current policies to mitigate mental health inequalities experienced by sexual minority youth have not yielded substantial results. In fact, we found that sexual minority youth continue to report significantly higher levels of psychological distress and victimisation compared to heterosexual peers in the latest age 23 MCS data (collected in 2023-24)(31). The lack of significant indirect effect via victimisation was unexpected. While it is more plausible that victimisation lies on the pathway between sexual identity and mental health, we did not test this as both variables were measured concurrently. Victimisation could also have occurred earlier in the pathway (prior to age 14) or the measures of victimisation do not fully capture their deleterious effect. Or the effect of victimisation is fully absorbed by concurrent mental health at age 17, which acts as the more proximal driver of HEA. Importantly both standard regression and the GSEM models mirror the same findings regarding victimisation. Nonetheless, our study highlights that substantially more is required to reduce sexual identity-related mental health inequalities across adolescence and early adulthood (providing access to LGBTQ affirmative care and support, recruiting LGBTQ teachers and staff in schools). HEA among gay/lesbian individuals despite elevated distress at age 17 may reflect compensatory achievement and minority resilience, in which academic investment and achievement serves as an adaptive coping mechanism and a pathway to potentially affirmative university environments(32, 33).Crucially, we found that mitigating age 17 psychological distress increased HEA across all sexual identities highlighting the importance of developing more effective policies to reduce mental health problems across adolescence as poor mental health in both early and late adolescence are negatively associated with HEA.

## Conclusion

The pathways between sexual identity and HEA differ by sexual minority subgroup. Adolescent psychological distress fully explained the lower HEA observed in bisexual youth and those of other sexual minority identities. Conversely, for gay and lesbian individuals, psychological distress masks an underlying academic advantage. Support strategies must focus on subgroup-specific mental health interventions to successfully reduce these long-term educational inequalities.

## Data Availability

The data used in this study is from the Millennium Cohort Study and the data can be downloaded via special license and after registering on the UK Data Service website (https://ukdataservice.ac.uk/) and agreeing to all terms and conditions. All data used in this study are completely anonymized for researchers and participants cannot be identified. Further information on the Millennium Cohort Study can be found on the website: https://cls.ucl.ac.uk/cls-studies/millennium-cohort-study/

## Acknowledgements

The Economic and Social Research Council funds the Centre for Longitudinal Studies (CLS) Resource Centre (ES/W013142/1) which provides core support for the CLS cohort studies. While the CLS Resource Centre makes these data available, CLS does not bear any responsibility for the analysis or interpretation of these data by researchers. The CLS cohorts are only possible due to the commitment and enthusiasm of their participants, their time and contribution is gratefully acknowledged.

## Declarations

### Disclosure statement

The authors report there are no competing interests to declare.

Author contributions (CRediT)

Conceptualisation: ARK, Methodology: ARK with input from all co-authors, Visualisation: ARK, Formal analysis: ARK, Writing, original draft: ARK, Writing, review & editing: All authors.

### Funding

ARK was partly funded by the National Institute for Health and Care Research (NIHR) Team Science Award (Ref: NIHR305175).

Data availability

The data used in this study is from the Millennium Cohort Study, and the data can be downloaded via special license and after registering on the UK Data Service website (https://ukdataservice.ac.uk/) and agreeing to all terms and conditions. All data used in this study are completely anonymized for researchers and participants cannot be identified. Further information on the Millennium Cohort Study can be found on the study’s website: https://cls.ucl.ac.uk/cls-studies/millennium-cohort-study/

### Ethical approval and consent to participate

Ethics approval for the MCS was obtained from the National Research Ethics Service Committee London— Central (reference 13/LO/1786). Informed parental consent was obtained in advance of data collection up to age 14 years. Cohort members ≥16 years provided verbal consent to take part in the study. Participants were able to refuse to participate in any element of data collection or withdraw from the study at any time. This study did not require ethical approval as it is a secondary data analysis of de-identified data protecting the identity of participants. This study conformed to the principles of the Helsinki Declaration.

