## Supplementary material for "Sexual Identity, Adolescent Psychological Distress, and Higher Education Attainment in a Contemporary UK Cohort: A longitudinal study": Tables

#### Supplemental Data File

### Supplemental Table 1. Original questions and scales

| Variables of interest used in this study | Question(s) in cohort member computer-assisted personal interview (CAPI), self-completion interview (CASI) or online questionnaire (CAWI) | Final version used in analysis | Comments |
|---|---|---|---|
| **Mental health at ages 14 & 17** | | | |
| Short Mood & Feelings Questionnaire (SMFQ)<br><br>At age 14 | For each question, please select the answer which reflects how you have been feeling or acting in the past two weeks.<br>-I felt miserable or unhappy<br>-I didn’t enjoy anything at all<br>-I felt so tired I just sat around and did nothing<br>-I was very restless<br>-I felt I was no good any more<br>-I cried a lot<br>-I found it hard to think properly or concentrate<br>-I hated myself<br>-I was a bad person<br>-I felt lonely<br>-I thought nobody really loved me<br>-I thought I could never be as good as other kids<br>-I did everything wrong | Binary (separately at each age):<br><br>1: 0-12: No psychological distress<br>2: 13-24: indicates psychological distress (symptoms of depression and anxiety) | Options for each answer (summary score range: 0-26)<br><br>0 Not true<br>1 Sometimes<br>2 True |
| Self-reported Kessler psychological distress (6 item)<br><br>At age 17 | “During the last 30 days about how often:<br><br>- did you feel so depressed that nothing could cheer you up?<br>- did you feel hopeless?<br>- did you feel restless or fidgety?<br>- did you feel that everything was an effort?<br>- did you feel worthless?<br>- did you feel nervous?” | Binary (separately at each age):<br><br>1: 0-12: No psychological distress<br>2: 13-24: indicates psychological distress (symptoms of depression and anxiety) | Each item coded 0-4 and total summed (range 0 to 24)<br><br>4. All of the time<br>3. Most of the time<br>2. Some of the time<br>1. A little of the time<br>0. None of the time |
| Sexual identity at age 17 | “Which of the following options best describes how you currently think of yourself?”<br>1 Completely heterosexual / straight<br>2 Mainly heterosexual / straight<br>3 Bisexual<br>4 Mainly gay or lesbian<br>5 Completely gay or lesbian<br>6 Other sexual identities<br>7 Don’t know<br>8 Prefer not to say (PNTS) | Categorical:<br><br>1 Completely heterosexual / straight<br>2 Mainly heterosexual / straight<br>3 Bisexual<br>4 Gay or lesbian<br>5 Other sexual identity groups/PNTS | |
| **Victimisation** | | | |
| Victimisation at ages 14 & 17 | “In the past 12 months has anyone done any of these things to you?” | Binary variable at each age: | |

| | | |
| --- | --- | --- |
| | Options:<br>1. Insulted/threatened/shouted, 2. Experiences of physical violence, 3. Hit or used a weapon, 4. Had something stolen and 5. Been sexually assaulted.<br><br>Response options for each question:<br>1. Yes<br>2. No | 1: No experiences of victimisation<br>2: Any experience of any kind of victimisation |
| Bullying at age 14 | At ages 11 & 14:<br>‘How often do other children hurt you/pick on you on purpose?’<br><br>“How often do your brothers or sisters hurt you or pick on you on purpose?”<br><br>Age 14 only:<br>“How often do other children bully you online” | Binary:<br>most days/weekly indicating frequent bullying vs. monthly/every few months/less often/never indicating less frequent/never bullied<br><br><br>Binary:<br>most days/weekly indicating frequent bullying vs. monthly/every few months/less often/never indicating less frequent/never bullied<br><br>A final categorical variable was created to indicate bullying frequency in early adolescence:<br>0: never bullied<br>1: bullied once<br>2: Bullied 2 times |

**Supplemental Table 2. Results for adjusted associations between main predictor (sexual identity), mediators (mental health and victimisation), and higher educational attainment (at age 23) or the three pathways (sexual identity→higher educational attainment, sexual identity→mental health at age 17, and sexual identity→victimisation at age 17) from the Generalised structural Equation Model (GSEM).**

| | **OR** | **p-value** | **95% CI** | |
|---|---|---|---|---|
| ***Higher educational attainment*** | | | | |
| **Sexual identity** | | | | |
| Heterosexual | **1** | | | |
| Mainly heterosexual | **1.30** | **0.002** | **1.09** | **1.54** |
| Bisexual | 1.00 | 0.993 | 0.81 | 1.25 |
| Gay/lesbian | **1.55** | **0.013** | **1.09** | **2.18** |
| Other identities | 0.83 | 0.335 | 0.56 | 1.22 |
| **Mental health at age 17** | | | | |
| **Psychological distress,** no | **1** | | | |
| Yes | **0.71** | **<0.001** | **0.61** | **0.83** |
| **Victimisation,** no | 1 | | | |
| Yes | 0.95 | 0.375 | 0.84 | 1.07 |
| **Mental health at age 17** | | | | |
| **Psychological distress,** no | | | | |
| Yes | **0.85** | **0.035** | **0.74** | **0.99** |
| **Bullying,** no | 1 | | | |
| Yes | 1.03 | 0.61 | 0.90 | 1.19 |
| **Victimisation,** no | | | | |
| Yes | 0.92 | 0.212 | 0.82 | 1.04 |
| **Sex at birth** | | | | |
| Male | **1** | | | |
| Female | **1.79** | **<0.001** | **1.62** | **1.99** |
| **Ethnicity** | | | | |
| White | **1** | | | |
| Non-White | **1.99** | **<0.001** | **1.72** | **2.32** |
| **Parental income** | | | | |
| Lowest quintile | **1** | | | |
| Quintile 2 | **1.42** | **0.001** | **1.15** | **1.73** |
| Quintile 3 | **2.05** | **<0.001** | **1.70** | **2.48** |
| Quintile 4 | **3.78** | **<0.001** | **3.13** | **4.57** |
| Highest quintile | **6.42** | **<0.001** | **5.31** | **7.77** |
| ***Psychological distress at age 17*** | | | | |
| **Sexual identity** | | | | |
| Heterosexual | **1** | | | |
| Mainly heterosexual | **2.18** | **<0.001** | **1.80** | **2.66** |
| Bisexual | **3.86** | **<0.001** | **3.10** | **4.81** |
| Gay/lesbian | **2.61** | **<0.001** | **1.86** | **3.63** |
| Other identities | **2.97** | **<0.001** | **2.10** | **4.22** |
| **Mental health at age 14** | | | | |
| **Psychological distress,** no | **1** | | | |
| Yes | **3.53** | **<0.001** | **3.03** | **4.10** |
| **Bullying at age 14,** no | **1** | | | |
| Yes | **1.32** | **<0.001** | **1.14** | **1.54** |

| | | | | |
|---|---|---|---|---|
| **Victimisation at age 14,** no | **1** | | | |
| Yes | **1.60** | **<0.001** | **1.38** | **1.86** |
| **Sex at birth** | | | | |
| Male | **1** | | | |
| Female | **1.75** | **<0.001** | **1.51** | **2.01** |
| **Ethnicity** | | | | |
| White | 1 | | | |
| Non-White | 0.88 | 0.178 | 0.73 | 1.06 |
| **Parental income** | | | | |
| Lowest quintile | 1 | | | |
| Quintile 2 | 1.02 | 0.857 | 0.80 | 1.30 |
| Quintile 3 | 0.80 | 0.051 | 0.64 | 1.00 |
| Quintile 4 | **0.68** | **0.001** | **0.54** | **0.85** |
| Highest quintile | **0.66** | **<0.001** | **0.53** | **0.83** |
| ***Victimisation at age 17*** | | | | |
| **Sexual identity** | | | | |
| Heterosexual | 1 | | | |
| Mainly heterosexual | **1.43** | **<0.001** | **1.22** | **1.68** |
| Bisexual | **1.79** | **<0.001** | **1.46** | **2.20** |
| Gay/lesbian | **1.58** | **0.006** | **1.15** | **2.20** |
| Other identities | 1.15 | 0.477 | 0.79 | 1.67 |
| **Mental health at age 14** | | | | |
| **Psychological distress,** no | **1** | | | |
| Yes | **1.52** | **<0.001** | **1.34** | **1.72** |
| **Bullying at age 14,** no | **1** | | | |
| Yes | **1.30** | **<0.001** | **1.15** | **1.46** |
| **Victimisation at age 14,** no | **1** | | | |
| Yes | **3.13** | **<0.001** | **2.80** | **3.49** |
| **Sex at birth,** male | **1** | | | |
| **Female** | **0.76** | **<0.001** | **0.69** | **0.85** |
| **Ethnicity** | | | | |
| White | **1** | | | |
| Non-White | **0.74** | **<0.001** | **0.64** | **0.86** |
| **Parental income** | | | | |
| Lowest quintile | 1 | | | |
| Quintile 2 | 1.14 | 0.196 | 0.93 | 1.38 |
| Quintile 3 | 1.12 | 0.292 | 0.90 | 1.38 |
| Quintile 4 | 1.17 | 0.087 | 0.98 | 1.40 |
| Highest quintile | 1.03 | 0.776 | 0.85 | 1.23 |

Numbers in bold indicate 95% CIs that do not include zero.

**Supplemental Figure 1. The directed acyclic graph (DAG) which informed the modelling strategy for the mediation analysis**

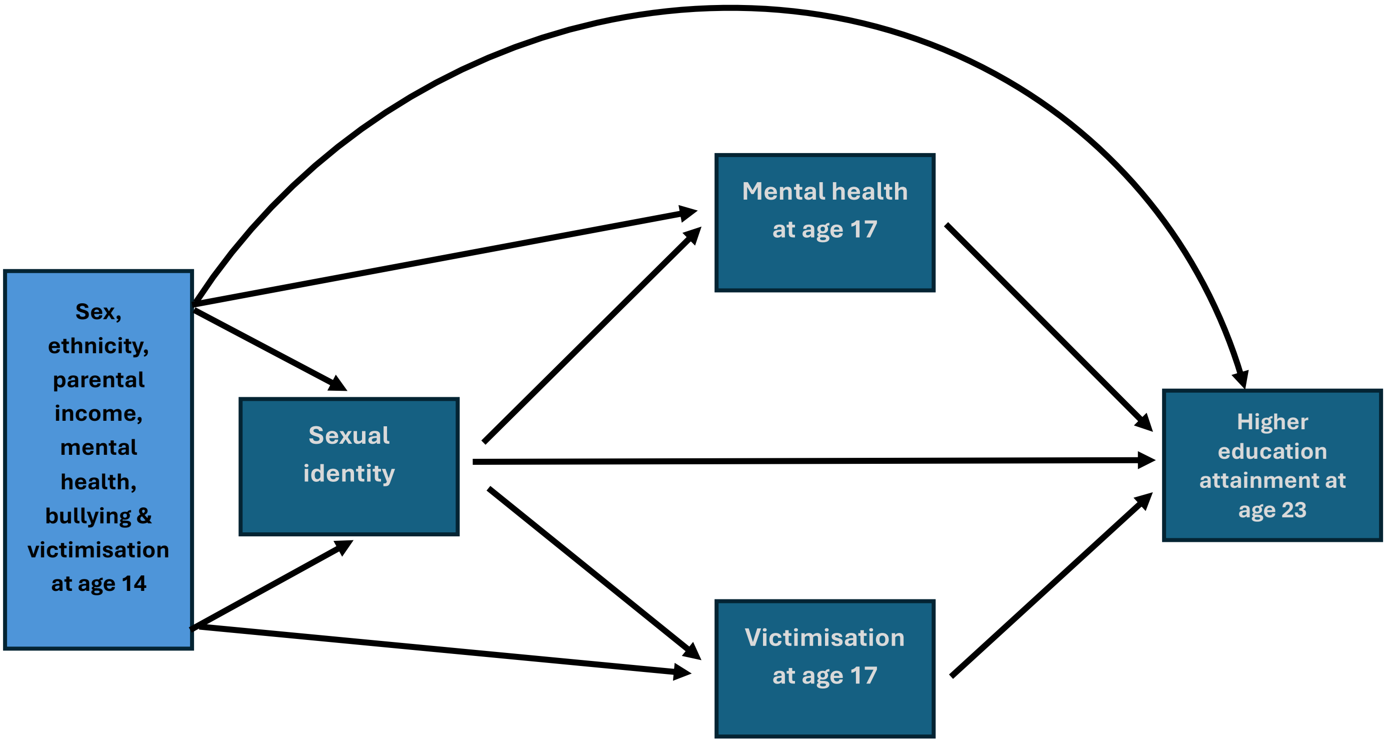

### Supplemental Methods

#### *Multiple imputation for missing data*

As with most longitudinal cohort studies, the MCS has experienced loss-to-follow-up. Missing data in the four sweeps (ages 11 to 23) was addressed using multiple imputation with chained equations assuming data missing at random ([MAR] and including 40 imputations)[1]. According to the MAR mechanism, systematic differences between the missing values and observed values can be explained by observed data, which can be assumed given the rich data available from birth in the British birth cohorts like the MCS[1, 2]. In addition to ethnicity and socioeconomic indicators, it is reasonable to assume that mental health conditions, body mass index, bullying and victimisation are MAR given their significant association with many variables including the wide range of health outcomes and health-risk behaviours available in addition to being collected across multiple sweeps[2]. The main purpose of imputation was to address missing data in health seeking behaviours, long-term illness, mental health indicators, bullying and victimisation, and BMI. If a study participant had data on at least one mental health indicator (psychological distress, self-harm, attempted suicide recorded at any age between 11 and 23) and bullying/victimisation (recorded at any age between 11 and 23), then the participant was included in the sample, and missing data was imputed. Ethnicity and parental income were available >98% of study participants and all participants had data on sex at birth. For the most variables, missing data was <22% and with higher levels of missingness observed for alcohol consumption (44%), mental wellbeing (32%), BMI (37%), loneliness (32%) and mental health outcomes (~30%) at age 23. However, missing data on these same variables was substantially lower at younger ages. The imputation model included a rich set of auxiliary variables including BMI, self-harm, attempted suicide, psychological distress, mental wellbeing, self-esteem, social support, number of close friends and life satisfaction (wherever available), smoking and alcohol consumption at ages 17 and 23, parental educational level at age 14, parental report of psychosocial distress in children at ages 11 and 14, and self-reported long-term illness recorded between ages 11 to 23, to help strengthen the quality of imputed data. Auxiliary variables with stronger associations with incompletely observed variables or the probability of data being missing, increases the potential for reducing bias[3]. Further, including both baseline (age 11) and longitudinal auxiliary variables (BMI, mental health, life satisfaction, mental wellbeing) increases the efficiency of imputing missing data[3]. Validity of the imputed dataset was verified by comparing all variables (means and SDs for continuous variables and proportions for categorical variables) between the complete case (CC) and imputed data (Supplemental Table 3). Post-imputation, the final study sample included 12,782 individuals. Proportions of individuals across the categories of key variables were very similar between CC and imputed samples (Supplemental Table 3).

**Supplemental Table 3. Comparison of complete case (CC) and multiply imputed (MI) data. Values are either percentages (for binary/categorical variables) or means (continuous variables)**

| **Covariate (age)** | **Complete case data** | | | **Imputed data** | | |
|---|---|---|---|---|---|---|
| **BMI, $Kg/m^2$** | **Mean** | **95 % CI** | | **Mean** | **95 % CI** | |
| BMI 11 | 18.84 | 18.73 | 18.94 | 19.25 | 19.18 | 19.32 |
| BMI 14 | 21.14 | 21.02 | 21.26 | 21.62 | 21.54 | 21.7 |
| BMI 17 | 22.98 | 22.84 | 23.12 | 23.52 | 23.43 | 23.61 |
| BMI 23 | 25.05 | 24.89 | 25.21 | 25.63 | 25.53 | 25.73 |
| **Mental health 14**[1] | 5.55 | 5.36 | 5.73 | 5.53 | 5.42 | 5.65 |
| **Mental health 17**[2] | 7.31 | 7.16 | 7.46 | 7.25 | 7.16 | 7.35 |
| **Mental health 23**[2] | 8.24 | 8.08 | 8.40 | 8.41 | 8.31 | 8.51 |
| **Mental wellbeing 17**[3] | 22.49 | 22.37 | 22.62 | 22.46 | 22.37 | 22.54 |
| **Mental wellbeing 23** | 23.84 | 23.7 | 23.97 | 23.4 | 23.3 | 23.49 |
| **Self-harm 23** | **Proportion** | **95 % CI** | | **Proportion** | **95 % CI** | |
| No | 0.77 | 0.76 | 0.79 | 0.80 | 0.79 | 0.80 |
| Yes | 0.23 | 0.21 | 0.24 | 0.20 | 0.20 | 0.21 |
| **Attempted suicide 23** | | | | | | |
| No | 0.90 | 0.89 | 0.91 | 0.89 | 0.89 | 0.90 |
| Yes | 0.10 | 0.09 | 0.11 | 0.11 | 0.10 | 0.11 |
| **Bullying 14** | | | | | | |
| No | 0.68 | 0.67 | 0.70 | 0.69 | 0.68 | 0.70 |
| Yes | 0.32 | 0.30 | 0.33 | 0.31 | 0.30 | 0.32 |
| **Victimisation 14** | | | | | | |
| No | 0.49 | 0.48 | 0.51 | 0.51 | 0.50 | 0.52 |
| Yes | 0.51 | 0.49 | 0.52 | 0.49 | 0.48 | 0.50 |
| **Victimisation 17** | | | | | | |
| No | 0.52 | 0.50 | 0.54 | 0.55 | 0.54 | 0.56 |
| Yes | 0.48 | 0.46 | 0.50 | 0.45 | 0.44 | 0.46 |
| **HEA (university degree completion) 23** | | | | | | |
| No | 0.52 | 0.51 | 0.54 | 0.62 | 0.61 | 0.63 |
| Yes | 0.48 | 0.46 | 0.49 | 0.38 | 0.37 | 0.39 |
| **Long-term illness 11**[4] | | | | | | |
| No | 0.88 | 0.87 | 0.89 | 0.86 | 0.84 | 0.88 |
| Yes | 0.12 | 0.11 | 0.13 | 0.14 | 0.12 | 0.16 |
| **Long-term illness 14** | | | | | | |
| No | 0.86 | 0.85 | 0.87 | 0.83 | 0.81 | 0.85 |
| Yes | 0.14 | 0.13 | 0.15 | 0.17 | 0.15 | 0.19 |
| **Long-term illness 17** | | | | | | |
| No | 0.84 | 0.83 | 0.86 | 0.82 | 0.82 | 0.83 |
| Yes | 0.16 | 0.14 | 0.17 | 0.18 | 0.17 | 0.18 |
| **Long-term illness 23** | | | | | | |
| No | 0.71 | 0.69 | 0.72 | 0.70 | 0.69 | 0.71 |
| Yes | 0.29 | 0.28 | 0.31 | 0.30 | 0.29 | 0.31 |

1. Mental health assessed using the Short Mood and Feelings Questionnaire (SMFQ), 2. Mental health assessed using the Kessler Psychological distress scale (K-6), 3. Warwick Edinburgh Mental Wellbeing scale. 4. Cohort member self-reported mental and/or physical long-term illness.
